# *WT1* Expression from a Routine Myeloid Panel to Make Acute Myeloid Leukemia Unlikely: A Preliminary Study

**DOI:** 10.64898/2026.12.06.26369766

**Authors:** Amanda Minafra Reys Lamas, Pedro Góes Mesquita, Felipe Magalhães Furtado, Lídia Freire Abdalla Nery, Rafael Henriques Jácomo, Gustavo Barcelos Barra, Angélica Amorim Amato

**Author notes:** **Correspondence:** Gustavo Barcelos Barra, Sabin Diagnóstico e Saúde, Brasília, Federal District, Brazil. These authors contributed equally to this work (Gustavo Barcelos Barra, Angélica Amorim Amato).

## Abstract

**Introduction:** Some myeloid sequencing panels quantify expression targets their reports omit. We explored whether they help recognize acute myeloid leukemia (AML) when the panel finds no AML-defining lesion.

**Methods:** In 248 consecutive samples from a single laboratory in Brazil (2023–2024), we retrospectively normalized *WT1*, *BAALC*, *MECOM*, *MYC* and *SMC1A* with DESeq2 to 2 reference genes chosen by geNorm. The reference standards were AML on the requisition and a blast count of *≥* 20%. The *WT1* cut-off was the Youden point.

**Results:** *WT1* separated AML best in marrow and in blood. In all samples, its area under the ROC curve (AUC) was 0.885, and *BAALC* came second at 0.825. The cut-off was 7.81 log_2_. Without an AML-defining lesion (199 samples, 39 AML), sensitivity and specificity were 79% and 87% against the requisition, and 95% and 82% against the blast count (137 samples, 20 AML). Below the cut-off, the negative predictive value was 95% (95% CI 90–97%) and 99% (94–100%), and the negative likelihood ratio 0.24 (0.13–0.44) and 0.06 (0.01–0.41). Against the requisition, adding *WT1* raised the AUC of the blast count from 0.905 to 0.949 in the 137 samples with a count, and that of the full panel result from 0.780 to 0.902 in all samples.

**Conclusion:** Low *WT1* could make AML unlikely without an additional sample or run. The cut-off should be confirmed prospectively before *WT1* is included in reports.

## 1 Introduction

Acute myeloid leukemia (AML) is classified and stratified largely by its genetic lesions [1, 2]. Targeted myeloid next-generation sequencing (NGS) panels, which report variants and fusions under standardized tiers, have become a routine test [3, 4]. Some of the lesions they detect define AML, namely *NPM1* mutations, in-frame bZIP *CEBPA* mutations and recurrent fusions [2, 5]. With them, the International Consensus Classification (ICC) diagnoses AML from 10% blasts, and the World Health Organization (WHO) classification mostly without a blast threshold [5, 6]. Biallelic *TP53* also defines AML in the ICC, but only with 20% or more blasts [5]. We call all of these AML-defining lesions. Without one, both classifications require 20% or more blasts. This threshold separates AML from myelodysplastic syndrome (MDS) with excess blasts, 2 diagnoses that lead to different treatments.

Many samples carry no AML-defining lesion, and the diagnosis then rests on that threshold. In the companion study of this cohort, about half of the AML requisitions had none [7]. Other Tier 1/2 variants then show a clonal myeloid process, but the same genes are mutated in MDS, myeloproliferative neoplasm (MPN) and AML, and their allele fraction measures the clone rather than the blast burden. Whether the disease is acute depends on the blast count. A centralized molecular laboratory often receives the sample without the myelogram or flow cytometry, so it may not have that count. Yet some panels also quantify expression targets in the RNA library prepared for fusion calling [8]. Expression read from such amplicon panels has been used to detect high *MECOM* in AML [9], but not to support the diagnosis. A target overexpressed in leukemic blasts could tell the laboratory whether the clonal disorder found by the panel is likely to be acute.

The panel studied here measures 5 such targets, *WT1*, *BAALC*, *MECOM*, *MYC* and *SMC1A*. *WT1*, the best known, is overexpressed in most AML and is followed as a marker of residual disease [10]. *BAALC* is expressed in CD34^+^ progenitors and falls as they differentiate [11], while *MECOM* is high in a minority of AML with a poor prognosis [12, 13]. *MYC* and *SMC1A* complete the set. As a diagnostic marker, *WT1* measured by quantitative polymerase chain reaction (qPCR) separated MDS or AML from cytopenias of other causes, in blood and in marrow [14–16]. Those studies used a separate assay and compared myeloid neoplasms with non-neoplastic cytopenias. None of the 5 targets is a WHO or ICC criterion [5, 6], and published panel results seldom report them [17–19]. Read from the panel itself, they would need no additional sample or run. Whether this read-out helps the laboratory tell AML from other myeloid neoplasms is unknown.

For the laboratory, a result that makes AML unlikely is useful because it ranks the samples that need the decisive tests. With a high negative predictive value, the laboratory could report that AML is unlikely while those tests are pending. Likelihood ratios also let each laboratory derive the predictive values at its own prevalence [20]. This study evaluated the 5 targets as diagnostic support for AML when the panel finds no AML-defining lesion. We studied the 248 consecutive samples of the companion study [7] against 2 references, AML named on the requisition and the blast count. Neither is perfect, since the requisition may record a hypothesis and the blast count may be missing or taken on another day. We asked 3 questions. (1) Which target best separates AML from non-AML samples, in marrow and in blood? (2) What predictive values does a single cut-off of that target give without an AML-defining lesion? (3) Does it add to the blast count and to the full panel result in discriminating AML?

## 2 Materials and Methods

### 2.1 Study Design and Population

This retrospective study used the cohort of the companion study [7]. It comprised consecutive samples tested with a myeloid NGS panel at a single clinical laboratory in Brasília, Brazil, from January 2023 to December 2024. Only the first sample of each patient was kept, and the exclusions are described in that study. Samples taken during treatment of MDS or MPN were kept.

### 2.2 Clinical and Laboratory Data

All data came from the laboratory information system. The blast count came from a separate request, collected up to 15 days before or after the panel. The myelogram or flow cytometry was preferred, and the blood smear review was used when neither was available. The count was on the same specimen type as the panel in 137 of 181 samples. Flow cytometry was coded as suggestive of AML or not from its written conclusion. The karyotype was obtained on marrow by G-banding, also when the panel ran on blood.

### 2.3 Next-Generation Sequencing

Sequencing and variant calling are described in the companion study [7]. In brief, DNA and RNA libraries were prepared with the AmpliSeq™ for Illumina® Myeloid Panel (Illumina, San Diego, CA, USA). The RNA library covers 29 fusion driver genes and the 10 genes of Section 2.6 [8]. Libraries were sequenced on the MiSeq® (Illumina) and, from July 2024, on the DNBSEQ-G400 (MGI Tech, Shenzhen, China). Variants were tiered by AMP/ASCO/CAP criteria as of strong or potential (Tier 1/2) or unknown (Tier 3) clinical significance [3].

### 2.4 Classification by Panel Result

As in the companion study [7], each sample was classified by the panel result alone as AML-defining lesion, non-defining variant or no Tier 1/2 variant. The AML-defining lesions were *NPM1* mutations, in-frame bZIP *CEBPA* mutations, the recurrent fusions listed by the ICC [5] and biallelic *TP53*. The accuracy of the cut-off was assessed in the 2 groups without an AML-defining lesion.

### 2.5 Reference Standards for AML

Each sample was classed as AML or non-AML under 2 reference standards. The main one was the requisition, with the diagnosis or diagnostic hypothesis written before the panel ran. Each sample was assigned to a single requisition group, AML, MDS, MPN, chronic myelomonocytic leukemia (CMML) or myeloid neoplasm without subtype. The AML group was classed as AML, and the other 4 groups as non-AML. Requisitions naming both AML and MDS were assigned to AML (5 samples). The second reference standard was the blast count. A count of *≥* 20%, which defines AML when no AML-defining lesion is present [5, 6], was classed as AML, and a lower count as non-AML. Samples without a blast count were left out of the analyses against the blast count.

### 2.6 Expression Targets and Selection of Reference Genes

Expression was counted in the RNA library prepared for fusion calling. The library targets 5 expression genes (*WT1*, *BAALC*, *MECOM*, *MYC* and *SMC1A*) and 5 control genes (*PUM1*, *PSMB2*, *TRIM27*, *FBXW2* and *EIF2B1* ), which were the candidate reference genes [8]. The DNA + RNA Amplicon app of BaseSpace Sequence Hub (Illumina) reported the raw reads of each gene. A read-out failed when no expression counts were reported. The candidates were ranked by geNorm, which removes at each step the gene with the highest average pairwise variation (M) and indicates by the pairwise variation (V) how many genes are needed [21]. geNorm was run with ctrlGene 1.0.1 and with NormqPCR 1.60.0 [22]. As a check, each candidate, as log_2_(counts per million total RNA reads + 1), was tested against 9 variables. The 6 clinical variables were requisition group, sex, age, blast percentage, number of cytogenetic abnormalities and highest Tier 1/2 variant-allele fraction. The 3 technical variables were specimen, sequencer and run date. Categorical variables were tested with the Kruskal–Wallis or Mann–Whitney test [23], and continuous ones with Spearman’s correlation [24]. The 45 *P* values were corrected together by the Benjamini–Hochberg method [25].

### 2.7 Normalization of Expression Targets

Size factors were estimated with DESeq2 by the median-of-ratios method, with the reference genes as the only control genes and the variant for zero counts [26]. The value of a target was log_2_(count*/*size factor + 1), so a target without reads scored 0. For a new sample, the size factor is the geometric mean of its *PUM1* and *PSMB2* reads, each divided by its normalization constant (Section 3.2). Normalized reads were the raw reads divided by the size factor, so that 1 log_2_ unit corresponds to a 2-fold difference.

### 2.8 Discrimination of the Expression Targets

For question 1, each target was assessed against the requisition and against the blast count. Discrimination was measured by the area under the receiver operating characteristic (ROC) curve (AUC), computed as the Mann–Whitney statistic [27]. It was computed in marrow, in blood and in all samples. In all samples, its 95% confidence interval (CI) came from 2000 bootstrap resamples. The target with the highest AUC was selected. The second-ranked target was compared with it by Spearman’s correlation and by the gain in AUC when added to it. The gain was the AUC of an unpenalized logistic regression with both targets minus that with the first alone, in the same samples [28]. Its CI came from 2000 bootstrap resamples, with both models refitted in each.

### 2.9 Cut-Off and Diagnostic Accuracy of *WT1*

For question 2, the *WT1* cut-off was the Youden point [27]. It was taken from the ROC curve against the requisition in all 248 samples and truncated to 2 decimals. The Youden point was also determined against the blast count in the samples without an AML-defining lesion. Accuracy was assessed in the samples without an AML-defining lesion, overall, in marrow and in blood. Sensitivity, specificity and positive and negative predictive values (PPV, NPV) had Wilson 95% CIs [20]. Positive and negative likelihood ratios (LR+, LR*−*) had log-method CIs [20], and the AUC had a bootstrap CI. Optimism was estimated by 5-fold cross-validation repeated 20 times. In each repetition, the cut-off was relearned on 4 folds and applied to the fifth [29].

### 2.10 Sensitivity Analyses

Against the requisition, the accuracy of the cut-off was also assessed in the samples that had neither a blast count nor flow cytometry. Against the blast count, it was assessed in the samples with the count on the same specimen type as the panel. Under both references, 4 alternative definitions were tested. These counted a single *TP53* variant at *≥* 10% as AML-defining, moved biallelic *TP53* as the only lesion to the group without one, excluded samples taken during treatment of MDS or MPN, or kept all samples except repeats and failed RNA read-outs. The AUC was also computed by sequencer.

### 2.11 Incremental Value of *WT1*

For question 3, the gain of *WT1* over each comparator was computed as in Section 2.8. The comparators were the blast percentage, in the samples without an AML-defining lesion and with a count, and the full panel result, in all samples. The full panel result comprised the AML-defining lesion, which includes the fusions, and 5 DNA variables. These were any Tier 1/2 variant, their number, the highest variant-allele fraction, a mutation in a myelodysplasia-related gene [7] and a *TP53* variant. The full panel result was also tested against the blast count. The contribution of *WT1* to each model was tested by the likelihood-ratio test [30]. The AUCs of *WT1* and of the blast count were compared by the paired DeLong test [27], and their correlation was measured by Spearman’s *ρ* [24].

### 2.12 Software

Size factors were estimated in R 4.3.3 with DESeq2 1.42.0, and geNorm was run in R 4.6.2. Other analyses used Python 3.11 with NumPy 2.4, SciPy 1.17 [31], pandas 2.3, statsmodels 0.14 and scikit-learn 1.9 [28]. Figures were drawn with Matplotlib 3.11. Random seeds were fixed for resampling.

### 2.13 Use of Artificial Intelligence

Claude (Anthropic; Claude Opus 5.5) helped write and check the analysis and figure code, cross-checked the numbers between the text, tables and figures, pointed out errors and inconsistencies and suggested language edits. It was not used to generate or modify data or to make diagnostic classifications. The authors reviewed, verified and edited all AI-assisted output and take full responsibility for the content.

## 3 Results

### 3.1 Most samples had no AML-defining lesion, and the 2 references agreed in 89%

The cohort comprised the 248 samples of the companion study [7] (**Table 1**; **Figure S1**). The requisition named AML in 75 (30%) and another myeloid neoplasm in 173, and 159 samples (64%) were blood. A blast count was on record for 181 samples (73%), and 46 of them had *≥* 20% blasts. The blast count, flow cytometry and karyotype were all on record for only 38% (60/159) of blood samples, against 65% (58/89) of marrow samples.

**Table 1:** Cohort characteristics, by AML on the requisition.

| **Characteristic** | **Overall** | **AML** | **Non-AML** |
|  | (n = 248) | (n = 75) | (n = 173) |
|---|---|---|---|
| *Non-AML requisition group* |  |  |  |
| MDS, n (%) | 108 (44) | – | 108 (62) |
| MPN, n (%) | 47 (19) | – | 47 (27) |
| CMML, n (%) | 7 (3) | – | 7 (4) |
| Myeloid neoplasm without subtype, n (%) | 11 (4) | – | 11 (6) |
| *Demographic & specimen* |  |  |  |
| Age (y), median (IQR) | 66 (53–75) | 62 (50–74) | 67 (55–75) |
| Female sex, n (%) | 129 (52) | 42 (56) | 87 (50) |
| Bone-marrow specimen, n (%) | 89 (36) | 41 (55) | 48 (28) |
| MiSeq platform, n (%) | 169 (68) | 53 (71) | 116 (67) |
| *Diagnostic tests on record* |  |  |  |
| Blast count available, n (%) | 181 (73) | 64 (85) | 117 (68) |
| Blast % (when counted), median (IQR) | 1.4 (0.0–20.2) | 33.4 (15.7–61.7) | 0.0 (0.0–1.6) |
| In marrow, median (IQR) | 5.1 (1.2–26.1) | 26.4 (10.7–56.0) | 1.6 (0.4–3.2) |
| In blood, median (IQR) | 0.0 (0.0–10.7) | 38.3 (25.0–75.6) | 0.0 (0.0–0.6) |
| Karyotype available, n (%) | 149 (60) | 48 (64) | 101 (58) |
| Flow cytometry available, n (%) | 162 (65) | 61 (81) | 101 (58) |
| All three tests, n (%) | 118 (48) | 43 (57) | 75 (43) |
| *Panel result* |  |  |  |
| AML-defining lesion (*NPM1*, *CEBPA* bZIP, recurrent fusion or biallelic *TP53*), n (%) | 49 (20) | 36 (48) | 13 (8) |
| No AML-defining lesion; non-defining variant, n (%) | 123 (50) | 34 (45) | 89 (51) |
| No AML-defining lesion; no Tier 1/2 variant, n (%) | 76 (31) | 5 (7) | 71 (41) |

AML and non-AML follow the diagnosis or diagnostic hypothesis on the requisition (Section 2.5). Blast % came from the myelogram, flow cytometry or blood smear review closest to the panel, within 15 days (Section 2.2). –, not applicable. AML, acute myeloid leukemia. CMML, chronic myelomonocytic leukemia. IQR, interquartile range. MDS, myelodysplastic syndrome. MPN, myeloproliferative neoplasm.

The panel found an AML-defining lesion in 49 samples, 36 of them with AML on the requisition. The remaining 199 samples had no AML-defining lesion, and 39 of these had AML on the requisition.

The 2 reference standards agreed in 161 of the 181 samples with a blast count (89%). Most disagreements were AML requisitions with fewer than 20% blasts, 19 of the 64 with a count. Only 1 non-AML requisition had *≥* 20% blasts. Without an AML-defining lesion, 21 of the 39 AML requisitions were corroborated on record by a blast count of *≥* 20% or by flow cytometry.

### 3.2 *WT1* separated AML best in marrow and in blood

geNorm removed *TRIM27*, *EIF2B1* and *FBXW2* in turn, and *PUM1* and *PSMB2* were the most stable pair (*M* = 0.32; **Figure S2**). The pairwise variation *V*_2_*_/_*_3_ was 0.145, below 0.15, so 2 reference genes sufficed. Neither gene had a detectable association with any of the 9 variables (*q >* 0.05). By contrast, *FBXW2* varied with requisition group, sex, blast percentage and number of cytogenetic abnormalities, and *TRIM27* with requisition group, specimen and blast percentage. The normalization constants were 20,760 for *PUM1* and 28,269 for *PSMB2*. *WT1* had no reads in 48 samples, all with reads in the 2 reference genes.

For question 1, *WT1* had the highest AUC of the 5 targets in marrow and in blood under both references (**Figure 1**A,B). Its median was 12.0 log_2_ in AML and 3.6 in non-AML samples. Against the requisition, its AUC was 0.83 in marrow and 0.89 in blood. Against the blast count, it was 0.84 and 0.90. *MECOM* was lower in AML in both specimens and under both references (AUC 0.22 to 0.41), and *MYC* and *SMC1A* separated AML weakly or inconsistently (AUC 0.39 to 0.77). In all samples, *WT1* reached an AUC of 0.885 (95% CI 0.833–0.931), followed by *BAALC* at 0.825 (0.752–0.889) (**Figure 1**C).

**Figure 1:**
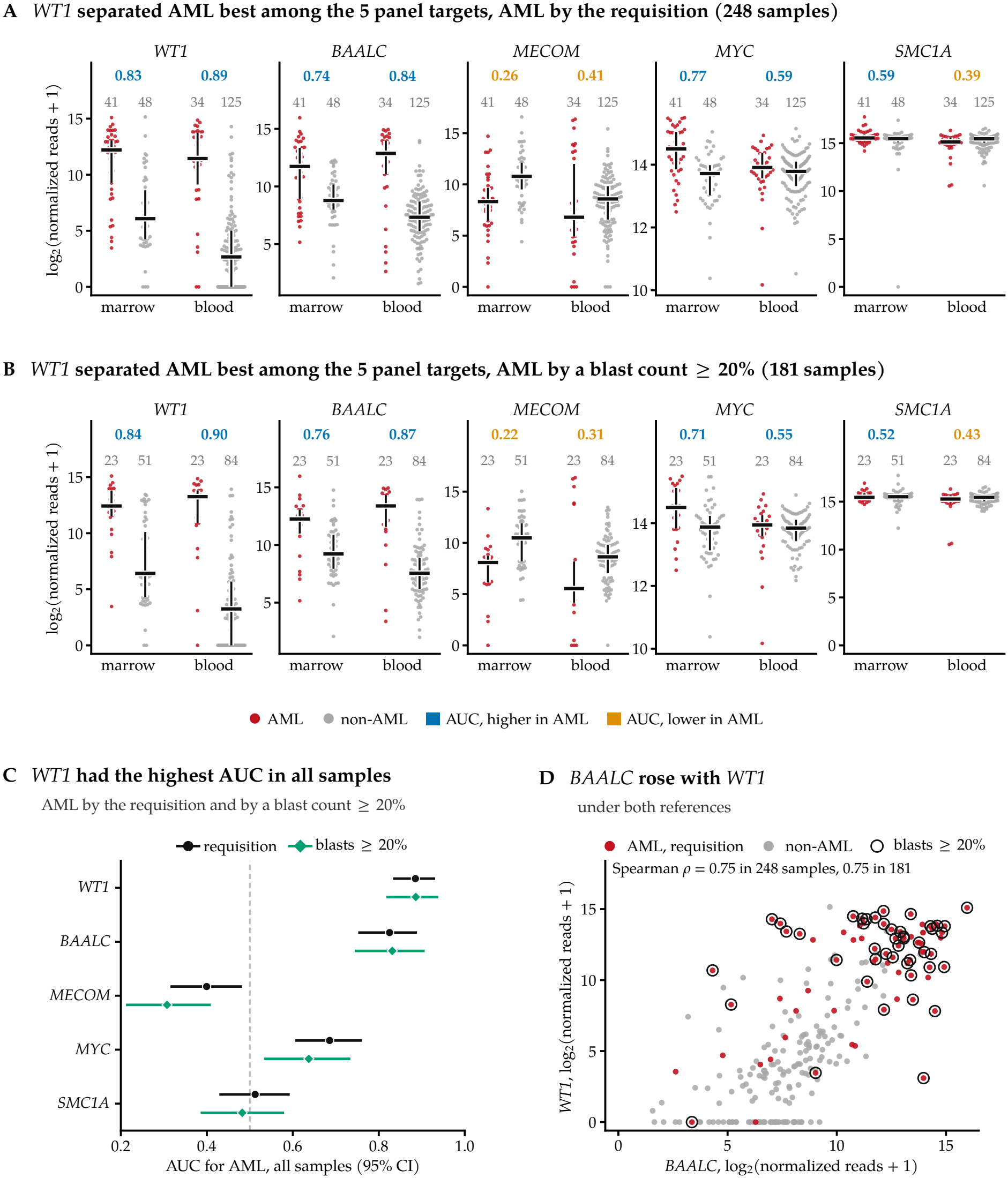
*WT1* separated AML best, in marrow and in blood, under both references. (**A**,**B**) Of the 5 panel targets, *WT1* had the highest AUC for AML (red) against non-AML samples (grey) in each specimen, both against AML named on the requisition (**A**) and against a blast count of *≥* 20% (**B**, the 181 samples with a count). AUCs are blue when expression was higher in AML and orange when lower, as for *MECOM* in both specimens and *SMC1A* in blood. Bars show the median and interquartile range, and points at zero are samples without reads. (**C**) In all samples, *WT1* had the highest AUC under both references (black, requisition; green, blast count; bootstrap 95% CI), and *BAALC* came second. (**D**) *BAALC* rose with *WT1* in each sample (Spearman *ρ* in all 248 samples and in the 181 with a count). Red, AML on the requisition; black ring, blast count *≥* 20%.

The order was the same against the blast count (181 samples, 46 AML), with 0.886 (0.817– 0.938) for *WT1* and 0.831 (0.744–0.907) for *BAALC*. *BAALC* rose with *WT1* (Spearman *ρ* = 0.75; **Figure 1**D) and added nothing to it, either against the requisition (+0.004, 95% CI *−*0.004 to +0.023) or against the blast count (+0.006, *−*0.005 to +0.042). Without an AML-defining lesion, *BAALC* alone had an AUC of 0.850 against the requisition and 0.979 against the blast count.

### 3.3 Without an AML-defining lesion, *WT1* below the cut-off made AML unlikely under both references

For question 2, the Youden point was 7.818 log_2_, and the cut-off was set at 7.81 log_2_, about 220 normalized reads. It was the same against the blast count without an AML-defining lesion. In these samples, the AUC of *WT1* was 0.872 (95% CI 0.805–0.932) against the requisition and 0.912 (0.832–0.972) against the blast count. The cut-off detected 79% (31/39) of AML against the requisition and 95% (19/20) against the blast count, with a specificity of 87% (139/160) and 82% (96/117) (**Figure 2**C). Below the cut-off, the NPV was 95% (139/147; 95% CI 90%–97%) and 99% (96/97; 94%–100%), and the LR*−* was 0.24 (0.13–0.44) and 0.06 (0.01–0.41). Above it, the PPV was 60% (31/52) and 48% (19/40), and the LR+ was 6.1 (3.9–9.3) and 5.3 (3.5–7.9) (**Figure 2**A–C). A result below the cut-off thus lowered the proportion of AML from 20% to 5% against the requisition and from 15% to 1% against the blast count. Relearned on training folds, the cut-off gave a held-out sensitivity of 77%, an NPV of 94% and a PPV of 59% against the requisition. Against the requisition, the NPV was 86% (31/36) in marrow and 97% (108/111) in blood (**Figure 2**A,C). Against the blast count, it was 100% (28/28; 95% CI 88%–100%) in marrow and 99% (68/69; 92%–100%) in blood (**Figure 2**B,C).

**Figure 2:**
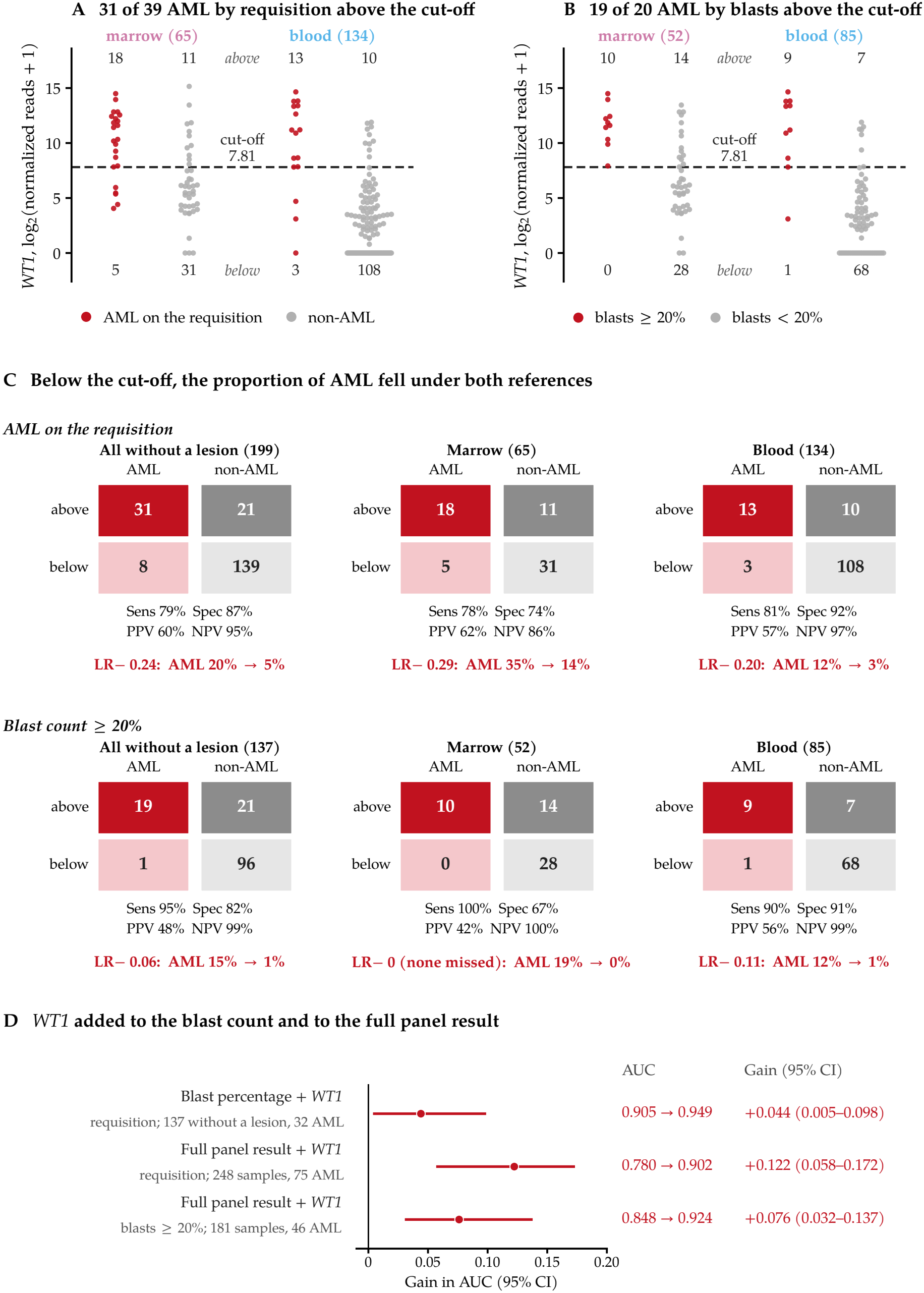
Without an AML-defining lesion, *WT1* below the cut-off made AML unlikely, and *WT1* added to the blast count and to the full panel result. (**A**,**B**) Of the AML without an AML-defining lesion, 31 of 39 named on the requisition (**A**) and 19 of 20 with a blast count of *≥* 20% (**B**) were above the cut-off (dashed line, 7.81 log_2_). AML is in red and non-AML samples in grey, with the numbers above and below the cut-off in each specimen. (**C**) Below the cut-off, the proportion of AML fell from 20% to 5% against the requisition and from 15% to 1% against the blast count (in red, with the LR*−*). Against the requisition, the LR*−* was 0.20 in blood and 0.29 in marrow, and in marrow no AML

Below the cut-off, 8 AML requisitions were missed. Only 1 of them was corroborated on record, with 22.4% blasts, and it was also the only AML missed against the blast count. Conversely, 8 of the 12 AML requisitions with fewer than 20% blasts were above the cut-off (67%), against 13% of the non-AML samples. The proportion above the cut-off rose with the blast count, from 10% of samples with fewer than 5% blasts to 69% of those with 5% to 19% and 95% of those with 20% or more.

In the sensitivity analyses, the NPV ranged from 93% to 95% against the requisition and from 98% to 100% against the blast count. In the 101 samples with the count on the same specimen type as the panel, sensitivity was 100% (15/15; 95% CI 80%–100%), specificity 83% (71/86; 73%–89%) and NPV 100% (71/71; 95%–100%). The AUC was 0.886 on the MiSeq and 0.880 on the DNBSEQ-G400.

### 3.4 *WT1* added to the blast count and to the full panel result

For question 3, *WT1* rose with the blast percentage in the 181 samples with a count (Spearman *ρ* = 0.74). In the 137 samples without an AML-defining lesion and with a count (32 AML on the requisition), the 2 had similar AUCs (0.900 against 0.905, difference *−*0.006, 95% CI *−*0.081 to +0.070; *P* = 0.884). Together, they did better than the blast count alone, with an AUC of 0.949 (+0.044, 95% CI +0.005 to +0.098; **Figure 2**D).

*WT1* also added to the full panel result, from 0.780 to 0.902 in all samples (+0.122, +0.058 to +0.172) and from 0.848 to 0.924 against the blast count (181 samples, 46 AML; +0.076, +0.032 to +0.137). In all 3 models, *WT1* remained associated with AML by the likelihood-ratio test (*P* = 0.022 with the blast percentage, and *P <* 0.001 with the full panel result under both references).

## 4 Discussion

This preliminary study read *WT1* from the RNA library of a routine myeloid panel and tested it against other myeloid neoplasms rather than benign cytopenias. For question 1, *WT1* separated AML best of the 5 targets, with an AUC of 0.885 in all samples. For question 2, when the panel found no AML-defining lesion, a single cut-off gave an NPV of 95% against the requisition and 99% against the blast count, with an LR*−* of 0.24 and 0.06. For question 3, *WT1* matched the blast count in discrimination and added to both the blast count and the full panel result.

The answer to question 1 fits what is known of *WT1*. In a standardized European LeukemiaNet assay, *WT1* was overexpressed in most of 620 AML at diagnosis [10]. Normal marrow expresses more *WT1* than normal blood [10]. This background explains why *WT1* separated AML better in blood than in marrow here, with an AUC of 0.89 against 0.83 and a specificity of 92% against 74%. *BAALC* came second, but it rose with *WT1* (*ρ* = 0.75) and added nothing to it, which suggests that both follow immature cells [11, 32]. *MECOM*, high only in a minority of AML [12], did not separate AML and was even lower in it.

For question 2, earlier qPCR studies compared myeloid neoplasms with other cytopenias. In blood from 47 patients with pancytopenia, *WT1* detected AML or MDS with a sensitivity of 78% and a specificity of 90% [15]. In marrow, it separated MDS with few blasts from cytopenias of other causes [16]. In MDS, it exceeded the normal level in all cases with excess blasts or secondary AML and rose with the blast percentage [14]. Our comparison was harder, AML against other myeloid neoplasms that are mostly clonal. *WT1* still reached a sensitivity of 79% to 95% and a specificity of 82% to 87%.

The answer to question 2 has 2 sides. A result above the cut-off is not a diagnosis. With a PPV of 60% and 48%, it calls for the tests that decide the question. Many positives had 5% to 19% blasts, so a positive result points to excess blasts rather than to AML itself. This range includes the ICC category of MDS/AML, with 10% to 19% blasts [5]. The predictive values also depend on the prevalence of AML in this cohort, 20% and 15%, whereas the likelihood ratios carry over to other laboratories. On the usual scale, an LR+ of 5 to 6 is a moderate effect, while an LR*−* of 0.24 is a small one and one of 0.06 a large one, although its 95% CI reached 0.41 [33]. *WT1* thus behaves as a rule-out test, like D-dimer in suspected deep-vein thrombosis, which is valued for excluding the disease and for selecting who needs the decisive test [34].

A result below the cut-off made AML unlikely but not impossible. A subset of AML has low *WT1*, and in 34 such AML, most carried clonal hematopoiesis or myelodysplasia-related mutations [35]. Of the 8 AML requisitions missed here, only 1 was corroborated on record. It was also the single AML missed against the blast count, with 22.4% blasts, just above the threshold. Against the requisition, the NPV was lower in marrow because AML was more frequent there, while the LR*−* was similar. Conversely, most AML requisitions with fewer than 20% blasts were above the cut-off. *WT1* and the blast count partly measure the same quantity, so each reference errs in its own direction. The requisition counts some samples with few blasts as AML, and the blast count may miss AML counted on another day or specimen.

For question 3, a real-world study found that *WT1* rose with the blast count, but that flow cytometry separated neoplastic from normal myeloid cells better [36]. Here, too, *WT1* followed the blast percentage and matched its AUC, yet it still added 0.044 to it. Its gain over the full panel result was larger, 0.122 against the requisition and 0.076 against the blast count. The variants and fusions show a clone but not its blast burden, which *WT1* follows.

These results suggest a use in routine. When no AML-defining lesion is found, the report could give *WT1* with its cut-off and LR*−*. A value below the cut-off would make AML unlikely, and a value above it would call for the myelogram or flow cytometry. This matters where those tests are missing, and here the blast count, flow cytometry and karyotype were all on record for only 38% of blood samples. *WT1* itself was missing only when the RNA read-out failed, in 7 of the 255 eligible samples (3%), and a new sample can be normalized with 2 fixed constants (Section 3.2). *BAALC* was not carried forward because *WT1* ranked first in all samples and, without an AML-defining lesion, against the requisition (0.872 against 0.850). Its AUC of 0.979 against the blast count in these samples is exploratory, but it could serve where *WT1* is not reported.

This study has limitations. It is retrospective, comes from a single laboratory and had no protocol, so its analyses are exploratory. The requisition may rest in part on the blast count, which would underestimate the increment of *WT1*. The cut-off and the gains in AUC were estimated on the same cohort. Without an AML-defining lesion, 62 of the 199 samples had no blast count and were left out of the analyses against it. The cut-off is specific to this panel and pipeline, and only 22 AML were sequenced after the change of sequencer. A laboratory without the blast count or flow cytometry could not be studied directly. Replicates were not measured, and *WT1* was not compared with a standardized qPCR assay. *WT1* had no reads in 48 samples, which places them below the cut-off. The blast count did not define the lineage of the blasts.

## 5 Conclusion

Of the 5 expression targets on the panel, *WT1* separated AML best under both references. When the panel found no AML-defining lesion, *WT1* below a single cut-off made AML unlikely, with an NPV of 95% against the requisition and 99% against the blast count and an LR*−* of 0.24 and 0.06. A result above the cut-off, with a PPV of 60% and 48%, calls for the tests that decide the diagnosis. *WT1* also added to the blast count and to the full panel result, without an additional sample, reagent or run. Before *WT1* is included in reports, the 7.81 cut-off should be confirmed in a prospective study of new samples.

## Author Contributions

Conceptualization, G.B.B., A.M.R.L. and R.H.J.; methodology, G.B.B. and A.M.R.L.; software, formal analysis and visualization, G.B.B.; validation, G.B.B. and R.H.J.; investigation and resources, A.M.R.L., P.G.M., F.M.F. and L.F.A.N.; data curation, A.M.R.L. and G.B.B.; writing—original draft preparation, G.B.B. and A.M.R.L.; writing—review and editing, all authors; supervision, G.B.B., R.H.J. and A.A.A.; project administration, G.B.B. All authors approved the final manuscript.

## Data Availability

The data are not publicly available because the research ethics committee did not approve their release, and individual-level genomic and clinical data are protected under Brazil's General Data Protection Law (LGPD). The analysis code, with synthetic data of the same structure, is available at https://github.com/gbbarra/wt1-myeloid-panel.

## Acknowledgments

The study was supported by in-kind contributions from Sabin Diagnóstico e Saúde, which granted access to its laboratory information system, the routinely generated sequencing data and its infrastructure; no test was performed for this study. The authors thank Anderson Coqueiro dos Santos, Nara Diniz Soares Pessoa, Ilária Cristina Sgardioli, Lorena de Melo Gama and Rosenelle Araújo Benício (Sabin Diagnóstico e Saúde) for their contributions to this study. The use of artificial intelligence is described in the Methods.

## Ethics Statement

The study was conducted in accordance with the Declaration of Helsinki and approved by the Research Ethics Committee of the Centro Universitário de Brasília (UniCEUB) (Plataforma Brasil CAAE 82029424.2.0000.0023). Patient consent was waived by the ethics committee owing to the retrospective analysis of de-identified data generated during routine clinical care.

## Supporting Information

Additional supporting information can be found online in the Supporting Information section. Figure S1: Study flow. Figure S2: Reference-gene selection.

