## Supplementary Figures S1 and S2 for "*WT1* Expression from a Routine Myeloid Panel to Make Acute Myeloid Leukemia Unlikely: A Preliminary Study"

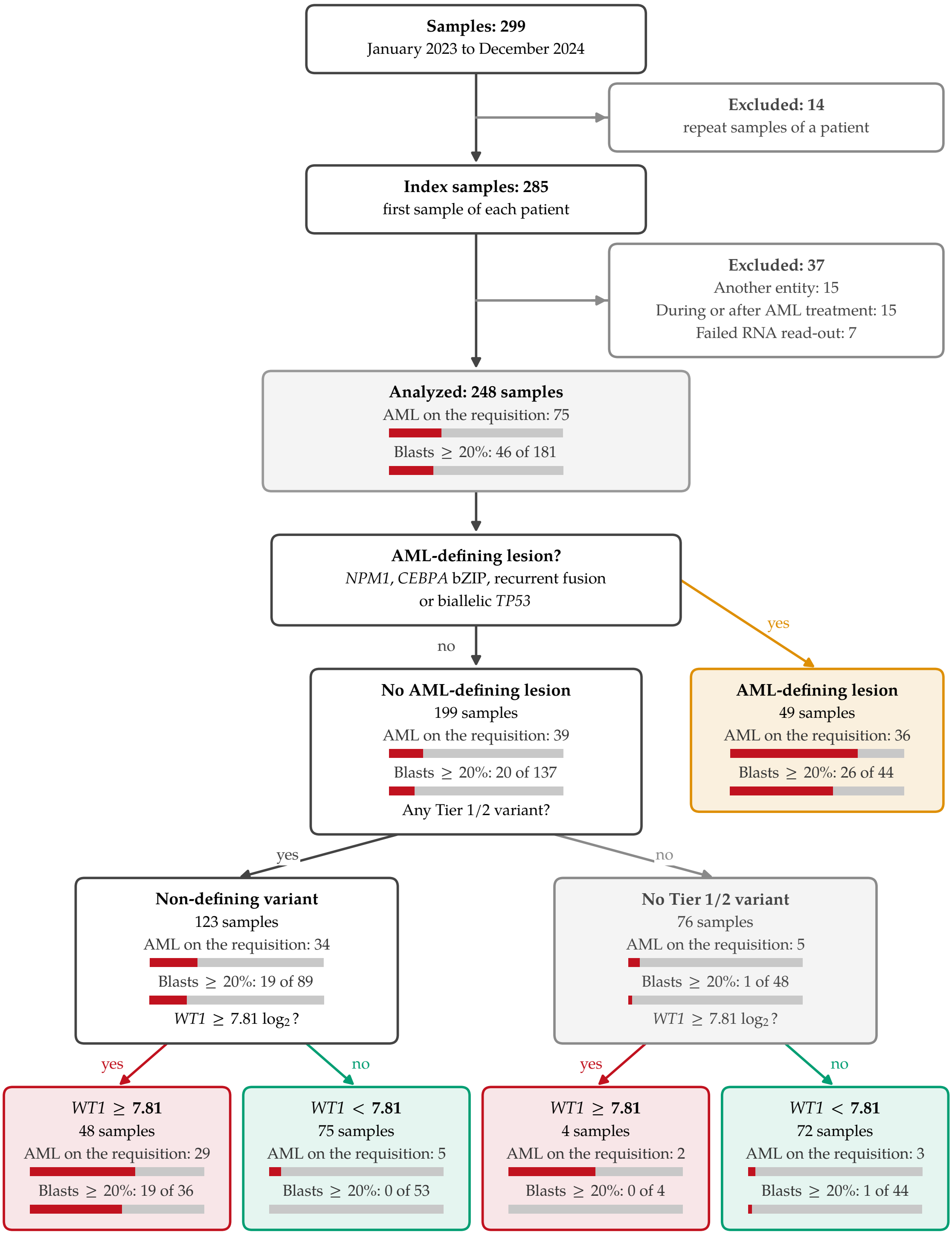



**Figure S1:** Study flow. Of 299 samples, 248 were analyzed, and 199 had no AML-defining lesion. In these 199 samples, *WT1* $\geq 7.81$ $\log_2$ held 31 of the 39 AML requisitions and 19 of the 20 samples with $\geq 20\%$ blasts. Each box gives the number of samples, the proportion with AML on the requisition (upper bar) and the proportion with $\geq 20\%$ blasts among those with a count (lower bar).

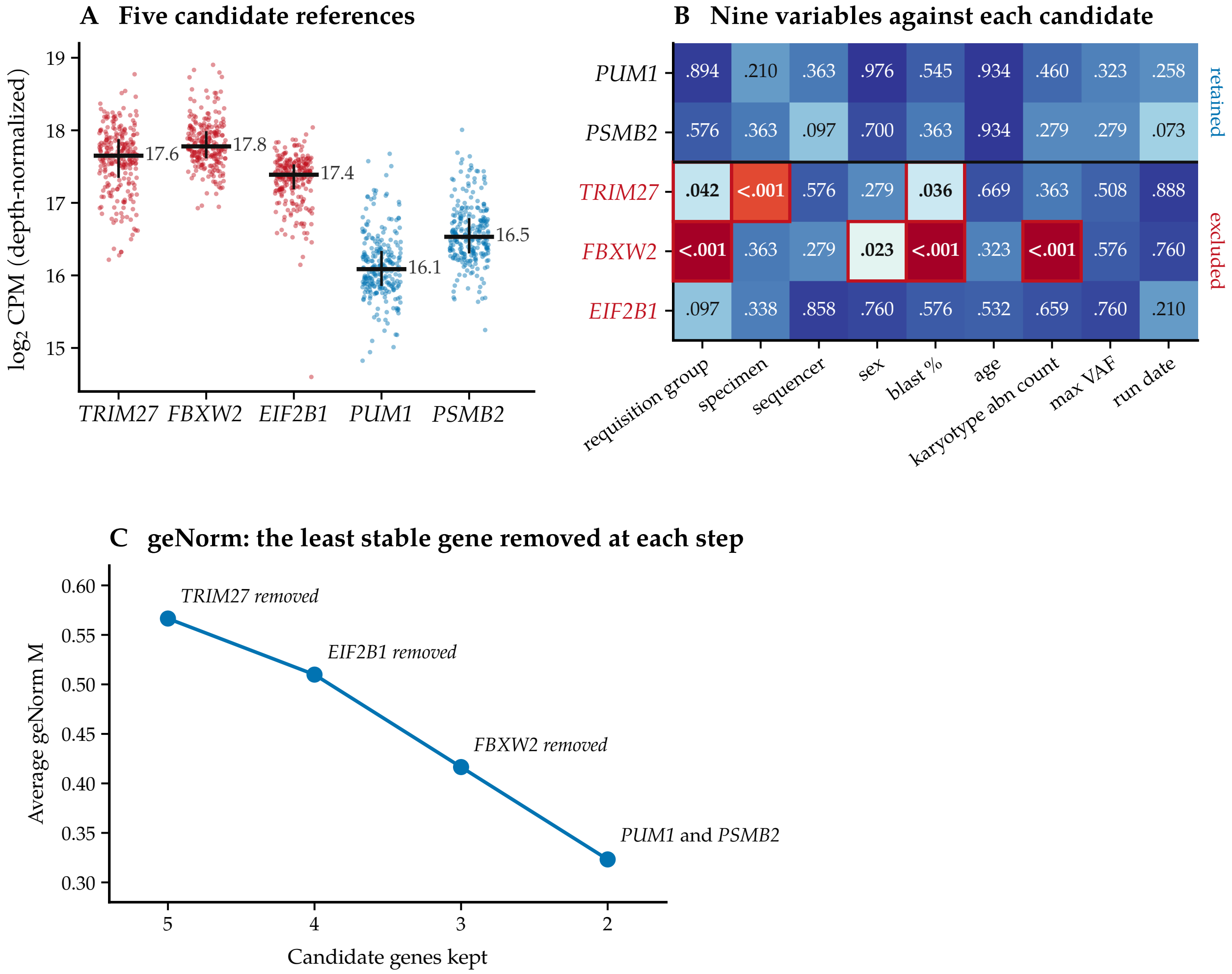



**Figure S2:** Reference-gene selection. *PUM1* and *PSMB2* were the most stable pair and had no detectable association with clinical or technical variables. (**A**) $\log_2$ counts per million total RNA reads (CPM) of the 5 candidates, with median and interquartile range. (**B**) Benjamini–Hochberg $q$ of each candidate against 9 variables (45 tests). Red boxes mark $q \leq 0.05$. *FBXW2* varied with requisition group, sex, blast percentage and number of cytogenetic abnormalities, and *TRIM27* with requisition group, specimen and blast percentage. (**C**) geNorm removed *TRIM27*, *EIF2B1* and *FBXW2* in turn, and the average $M$ fell from 0.57 with all 5 candidates to 0.32 with *PUM1* and *PSMB2*. $M$ is the average pairwise variation of a gene with the other candidates, so a lower $M$ means a more stable gene. Values below 0.5 are typical of stable reference genes in homogeneous samples, and values below 1.0 are accepted in heterogeneous samples (Vandesompele et al., Genome Biol 2002; Hellemans et al., Genome Biol 2007). The final pair was thus stable although the samples mixed blood and marrow and several myeloid neoplasms. $M$ falls at each step by design, because the least stable gene is removed, so the final value is what matters. All 5 candidates were not kept because *TRIM27* and *FBXW2* varied with requisition group and blast percentage (**B**), and a reference gene that changes with AML would bias the normalized targets. The pairwise variation $V_{2/3}$ was 0.145, below the usual limit of 0.15, so a third gene would not have changed the normalization factor. abn, abnormality; max VAF, highest Tier 1/2 variant-allele fraction.
